# Development and external validation of a 16-gene expression score for biochemical recurrence after radical prostatectomy: a retrospective multicohort study

**DOI:** 10.64898/2026.12.29.26371672

**Authors:** Stephen Opoku Asante, Riliwan Olanrewaju Ogunranti, Omogbolahan Adeola Adegboye, Daniel Olakunle Enisan, Seleem Oluwarantimi Amos, Jesulayomi Tolulope Adedeji, John Toluwani Oladele, Damilare Oreoluwa Kareem

## Abstract

Clinical and pathological variables predict biochemical recurrence after radical prostatectomy only in part, and few expression signatures were frozen before testing or compared with established tools. We developed a transcriptomic risk score under a pre-specified analysis plan in the prostate adenocarcinoma cohort of The Cancer Genome Atlas (422 patients, 51 recurrences), using elastic-net Cox regression on 1,743 tumour-versus-normal differentially expressed genes measurable on every validation platform. The model was frozen and scored without change in three independent prostatectomy cohorts from the Gene Expression Omnibus (294 patients, 104 recurrences) and in biopsies from 248 radiotherapy-treated men (exploratory). The primary test asked whether the score added to a clinical model of grade group, pathological stage, surgical margin and prostate-specific antigen. Secondary analyses compared it with the Cancer of the Prostate Risk Assessment post-surgical (CAPRA-S) score and a cell-cycle progression (CCP) proliferation score, and assessed discrimination, calibration and net benefit. The score comprised 16 genes, nine of them cell-cycle or mitotic; its optimism-corrected concordance index was 0.667 in development (0.608 by nested cross-validation). In the pooled validation cohorts (267 patients and 90 recurrences with complete data), the score added to the clinical model (hazard ratio 1.61 per standard deviation, 95% confidence interval 1.27–2.03; p < 0.0001) and to CAPRA-S (1.65, 1.33–2.06; Harrell’s C 0.74 to 0.77). Compared alone, the score added to the CCP score but not the reverse; with the clinical variables included, the CCP score kept independent information (1.51, 1.15–1.99) and the signature did not (1.22, 0.90–1.65). Adding the score changed net benefit little. In the radiotherapy cohort the score was associated with metastasis-free survival (1.89, 1.29–2.77). The frozen score validated against clinical variables and CAPRA-S, but its information largely overlaps that of a generic proliferation score; comparison with established genomic classifiers in prospective cohorts should precede any clinical use.

## Introduction

Prostate cancer accounted for 7.3% of the almost 20 million cancers diagnosed worldwide in 2022 [1]. For men treated by radical prostatectomy, a rising prostate-specific antigen (PSA) level, called biochemical recurrence (BCR), is usually the first sign that treatment has failed. BCR does not always herald lethal disease: its effect on survival is concentrated in men with a short PSA doubling time or high-grade tumours [2]. It nevertheless remains the earliest common endpoint by which the need for further treatment is judged. After surgery, the risk of recurrence is estimated from clinical and pathological variables. The Cancer of the Prostate Risk Assessment post-surgical (CAPRA-S) score, for example, adds points for PSA, pathological Gleason score, surgical margin, extracapsular extension, seminal-vesicle invasion and lymph-node invasion, and reached a concordance index of 0.77 among 3,837 men in the Cancer of the Prostate Strategic Urologic Research Endeavor (CaPSURE) registry [3]. Such scores leave room for tumour biology to add information.

Several tissue-based expression assays aim to provide it. The cell-cycle progression (CCP) score, an average over 31 proliferation genes, predicted BCR after prostatectomy independently of clinical variables [4] and added to CAPRA-S in a later prostatectomy cohort [5]. Other commercial assays target metastasis or adverse pathology, among them the Decipher genomic classifier and the 17-gene Genomic Prostate Score [6, 7]. A guideline of the American Society of Clinical Oncology (ASCO) found that few prostate cancer biomarkers had been tested rigorously in several cohorts. It endorsed their use only where the result is likely to change a clinical decision [8]. After prostatectomy, such decisions concern how closely PSA is monitored and whether adjuvant or early salvage radiotherapy is offered; they are made by urologists and oncologists.

Public datasets, above all the prostate adenocarcinoma cohort of The Cancer Genome Atlas (TCGA-PRAD) [9], make new expression signatures easy to build, but two problems limit their value. First, a model evaluated on the data it was tuned on overstates its performance, so only a model fixed in advance and tested on independent patients gives an honest estimate [10]. Second, proliferation dominates prognostic expression signals: in breast cancer, most random gene signatures of more than 100 genes predicted outcome, and adjusting for a proliferation metagene removed almost all of that association [11]. Outcomes are also unequal. Prostate cancer incidence and mortality vary by race and ethnicity, and African American men have among the highest rates in the world, for reasons that include access to care as well as biology [12]. Few Black patients are represented in the genomic datasets from which signatures are built [13], so how a signature performs in these men is rarely known.

A new signature should therefore be judged by what it adds to clinical tools and to a proliferation score, not by its association with outcome alone. We developed a transcriptomic score for BCR in TCGA-PRAD under a written analysis plan, froze it before any validation data were analysed, and tested it in three independent prostatectomy cohorts. The primary question was whether the score adds to standard clinical variables. Secondary questions were whether it adds to CAPRA-S and to a proliferation score built from the CCP genes. The tumour-versus-normal genes from which it was built were first re-derived in TCGA-PRAD and replicated in two independent cohorts.

## Materials and methods

### Study design, analysis plan and reporting

This is a retrospective analysis of public, de-identified data. A transcriptomic risk score for biochemical recurrence (BCR) after radical prostatectomy was developed in TCGA-PRAD, frozen, and validated without change in independent cohorts. Reporting follows TRIPOD+AI [14] and REMARK [15]; the completed checklists are S1 and S2 Checklists. A written statistical analysis plan (SAP v1.0; S1 Appendix) fixed the cohorts, endpoints, candidate genes, model, validation analyses and stop rules. It was approved before the model was fitted and before any validation expression value was linked to an outcome. Every departure from the plan, and every decision taken after it, was recorded with its date and reason in a decision log kept with the code. The study was not registered in a public registry; the plan and the decision log are released with the code. Before the model was frozen, validation files were opened only to read platform annotations, gene or probe lists and the sample annotations needed for eligibility. One gene, *TROAP*, had been examined for association with BCR in GSE70768 and GSE70769 before the plan was written. All *TROAP* analyses are therefore reported as exploratory. Patients and members of the public were not involved in the design, analysis, interpretation, reporting or dissemination of this research, which used only publicly available, de-identified data.

### Ethics statement

This retrospective study analysed publicly available, de-identified data from The Cancer Genome Atlas and the Gene Expression Omnibus. Ethical approval and informed consent were obtained by the original studies before the data were deposited. No participants were recruited, and no further ethical approval was required for this secondary analysis. The data were accessed for research purposes between 18 September 2026 and 24 December 2026, and the authors had no access to information that could identify individual participants during or after data collection.

### Data sources

TCGA-PRAD RNA-seq gene counts (STAR, unstranded) for primary tumours and solid-tissue normals were downloaded from the Genomic Data Commons (Data Release 46.0, 10 August 2026) with TCGAbiolinks [16, 17]. The download comprised 553 files (501 tumour, 52 normal) from 497 patients and 60,660 genes. Clinical and follow-up data for TCGA-PRAD came from cBioPortal (studies prad_tcga, prad_tcga_pub and prad_tcga_pan_can_atlas_2018) [18, 19]. The progression-free interval was taken from the TCGA Pan-Cancer Clinical Data Resource [20]. Validation and replication series were downloaded from the Gene Expression Omnibus (GEO) as deposited. Each file was checked against an MD5 checksum recorded before scoring (S1 Table).

### Cohorts and eligibility

The development cohort was TCGA-PRAD [9], with one primary-tumour profile per patient. Where a patient had several tumour aliquots, vial A was kept, then the barcode that sorts last in C-locale order; four vial-B replicates were dropped. Of 497 patients with a tumour profile, two who had received neoadjuvant treatment were excluded, leaving 495. Three cohorts of radical prostatectomy specimens formed the primary validation set: the public series with genome-wide expression and BCR follow-up that met the plan’s criteria. Three other GEO series were set aside at the eligibility check, before the model was frozen, because they lacked BCR times (GSE229904), outcomes (GSE79956) or messenger RNA profiles (GSE135535).

GSE70768 (Cambridge; fresh-frozen tissue; Illumina HumanHT-12 v4) contributed its 112 primary prostatectomy tumours; its benign and castration-resistant samples were not used [21]. GSE70769 (Stockholm; Illumina HumanHT-12 v4; selected by its investigators for a 50% relapse rate) contributed the 92 tumours with a BCR status and a positive follow-up time [21]. GSE54460 (formalin-fixed, paraffin-embedded tissue from prostatectomies performed in 1987–2006 at three centres in Atlanta, Toronto and Tampa; RNA-seq, FPKM) contributed one library per patient, 100 patients, keeping the original library for the six patients sequenced twice [22]. GSE116918 (Belfast; formalin-fixed, paraffin-embedded diagnostic biopsies from 248 patients who began radical radiotherapy in 2005–2009, all but one with androgen deprivation; Almac array, GPL25318) was an exploratory cohort, used for Model A only [23]. Two series without outcomes served for discovery replication: GSE69223, 15 tumour and adjacent-normal pairs on Affymetrix HG-U133 Plus 2.0 [24], and the 73 GSE70768 tumours with matched benign tissue. In each validation cohort the eligible tumours defined the set over which genes were standardised. The survival set excluded patients with BCR at time zero (PSA persistence after surgery; nine in GSE54460) or without a follow-up time (one in GSE70768). Survival sets held 111 patients with 19 events (GSE70768), 92 with 45 (GSE70769), 91 with 40 (GSE54460) and 248 with 56 (GSE116918).

### Endpoints

The primary endpoint was BCR-free survival in months (days divided by 30.4375). In TCGA-PRAD an event was a recorded biochemical recurrence, timed at the first BCR. Patients without BCR were censored at their most recent PSA test, the last time BCR-free status was measured, or at last contact where no PSA date was recorded (361 and 10 patients). Censoring at last contact would have overstated BCR-free follow-up: in patients with a PSA date, the last test fell a median of 11.9 months before last contact. TCGA times run from the date of pathological diagnosis, not surgery. Of the 495 patients, 422 were evaluable for BCR; 68 had no BCR status and 5 had a BCR without a date.

In the GEO cohorts BCR status and times were used as annotated: time to BCR for events, total follow-up otherwise. The source studies defined BCR after prostatectomy as a PSA persistently above 0.2 ng/mL or salvage radiotherapy (GSE70768 and GSE70769) [21], or as two PSA values above 0.2 ng/mL (GSE54460) [22]. After radiotherapy, GSE116918 defined it as a PSA rise of more than 2.0 ng/mL above the nadir followed by a further rise, and metastasis as radiological evidence of distant disease [23]. Outcomes were recorded by the source studies before, and without knowledge of, the score. Secondary endpoints were the progression-free interval in TCGA-PRAD (a sensitivity analysis) and metastasis-free survival in GSE116918 (exploratory). Follow-up was summarised by the reverse Kaplan–Meier method [25]. Treatment after surgery was not modelled: the TCGA-PRAD clinical table used here records radiation therapy after surgery for 39 of the 422 evaluable patients (no record for 148), and the GEO annotations of the prostatectomy series record no post-operative treatment, though salvage radiotherapy counts as BCR in GSE70768 and GSE70769.

### Tumour-versus-normal differential expression

Differential expression was tested in the 52 TCGA-PRAD patients with both a tumour and a solid-tissue normal profile. The normal sample was chosen by the same rule as the tumour, and the tumour was the profile kept for the analysis cohort. Genes with low counts were removed with edgeR’s filterByExpr (minimum count 10, minimum total count 15). Two paired analyses were run on the same genes. DESeq2 fitted ∼ patient + condition and tested tumour against normal by the Wald test, with unshrunken log2 fold changes [26]. edgeR fitted the same design after TMM normalisation and tested it by the quasi-likelihood F-test [27]. A gene was a consensus differentially expressed gene (DEG) if both methods gave a Benjamini–Hochberg false discovery rate (FDR) below 0.05 and an absolute log2 fold change of at least 1, in the same direction [28]. Ten established markers served as positive controls: *AMACR*, *HPN*, *PCA3*, *OR51E2*, *GOLM1* and *DLX1*, expected up in tumour, and *KRT5*, *KRT15*, *TP63* and *MSMB*, expected down.

### Replication, pathways and tissue composition

The rules for replication were fixed before any tumour-versus-normal value of the replication series was analysed. In GSE69223 the deposited values (MAS5, log2, normalised by the submitters) were used, because the raw file of one array is truncated in GEO. Probe sets annotated to a single Entrez Gene ID were averaged per gene, and limma fitted ∼ patient + tissue with robust empirical Bayes [29]. In GSE70768 the 73 tumours with matched benign tissue were compared with limma, modelling the within-patient correlation by duplicateCorrelation with robust, intensity-trended empirical Bayes. Each gene was represented by its highest-mean probe rated Perfect or Good in the probe re-annotation [30]. A consensus DEG replicated in a cohort if its FDR there, computed over all genes measured, was below 0.05 and its direction matched TCGA. Enrichment of replication was tested by Fisher’s exact test against the same rule applied to genes not differentially expressed in TCGA (DESeq2 FDR ≥ 0.05). Fold changes were compared by Spearman correlation.

Pathway enrichment used pre-ranked gene set enrichment analysis (fgsea; minimum set size 15, maximum 500) against the 50 MSigDB Hallmark gene sets [31, 32]. TCGA genes were ranked by the DESeq2 Wald statistic and array genes by the moderated t statistic. A set enriched in TCGA (FDR < 0.05) replicated if it reached FDR < 0.05 in a replication cohort with the same sign of the normalised enrichment score (NES). To separate tumour biology from tissue composition, ESTIMATE stromal and immune scores were computed for tumours and paired normals in all three cohorts [33]. Tumours and normals were compared by paired Wilcoxon signed-rank tests, with Benjamini–Hochberg adjustment over the six tests.

### Candidate genes

Model A, the primary model, drew its candidates from the consensus DEGs. They were restricted to protein-coding genes that could be scored in all three primary validation cohorts: at least one HumanHT-12 v4 probe rated Perfect or Good, and presence in the GSE54460 gene table. Genes were matched across platforms by Entrez Gene ID. GSE54460 rows were matched by their own Entrez IDs where these were current, otherwise by symbol and then alias, accepting unique matches only. Where several TCGA Ensembl IDs mapped to one Entrez gene, the covered one with the higher mean expression was kept. Model B, a pre-specified comparison, drew its candidates from the 5,000 protein-coding genes with the highest variance of tumour expression in TCGA that passed the same coverage filters. It had no tumour-versus-normal pre-filter, so it tests whether that filter helps or merely narrows the search. The plan kept Model A as the primary model whatever Model B showed.

### Expression processing and model fitting

Counts of the 495 tumours were filtered to genes with at least 10 counts in at least 10% of tumours and transformed with DESeq2’s variance-stabilising transformation, blind to the design. Each gene was standardised to mean 0 and SD 1 across all 495 tumours. Standardising over the whole cohort, not only the evaluable patients, uses no outcome information. Elastic-net Cox regression (glmnet, α = 0.5), which selects among many correlated predictors while shrinking their coefficients, was fitted on genes alone, with Efron’s method for tied event times [34, 35]. The penalty grid held 100 values on a log scale, from 5% above the largest penalty down to 5% of it, fixed once on the development data. This grid avoids the non-convergence of glmnet’s default grid at its smallest penalties. The penalty was the median lambda.1se over 100 repetitions of 10-fold cross-validation, with folds balanced for events. If lambda.1se kept no gene, the plan prescribed the median lambda.min instead. The final model was refitted at the chosen penalty on all 422 evaluable patients (seed 20261221); the risk score is its linear predictor, the sum of each gene’s coefficient times its standardised expression. As a development-only sensitivity analysis, Model A was refitted with α = 0.2 and α = 0.8, choosing each penalty from 20 repetitions of cross-validation. The development sample was fixed by the data available, 422 patients with 51 events, not by a sample size calculation. With 51 events among 1,743 candidate genes an unpenalised model was out of the question, so the model was penalised and its optimism estimated by resampling.

### Internal validation

Optimism was estimated by bootstrap resampling of the whole procedure, penalty selection included: 500 resamples for Model A and 200 for Model B [10]. Within each resample the penalty was chosen by the same rule from 5 repetitions of 10-fold cross-validation, not 100; the full number would have needed about 730,000 more model fits. Each resample’s optimism is its model’s Harrell’s C in the resample minus its C in the original data. The optimism-corrected C is the apparent C minus the mean optimism. A gene’s selection frequency is the share of resamples whose model kept it.

### Nested cross-validation (post hoc)

As a post hoc check of the bootstrap’s upper estimate, the whole development procedure was also evaluated by repeated nested cross-validation in TCGA-PRAD. The 422 patients were split into five folds balanced for events, ten times over. Within each training part the procedure was repeated in full: its own penalty grid, the penalty chosen by the same rule from 20 repetitions of 10-fold cross-validation (20 rather than 100, for computational reasons), and the refit. The 1,743 candidate genes, chosen without outcome data, and their standardisation across all 495 tumours were held fixed. Each held-out fold was scored with the model from its training part, giving 50 outer models in all. Discrimination was Harrell’s C of the pooled out-of-fold scores in each repeat, with each fold’s scores standardised by its own training scores so that the five models are comparable; the mean C within held-out folds is also given. Calibration was the Cox slope of the unstandardised out-of-fold score, which estimates the slope expected in new patients measured as in TCGA-PRAD. A gene’s selection frequency is the share of the 50 outer models that kept it.

### Model freeze

The models were frozen before any validation expression value was linked to an outcome. The signature genes, coefficients, standardisation constants, scoring function and platform rules were saved as R objects, committed to a Git repository and tagged model-frozen-v1 (commit 45f086dc433cec087350e54e9581c88eeed0feda, 22 December 2026, 23:26 UTC). The scoring script verified this tag before reading any outcome. Expression in the validation cohorts had been measured by the source studies years before this score was defined; the main texts of the papers cited for them do not say whether profiling was blind to outcome.

### Scoring the validation cohorts

In the HumanHT-12 cohorts the deposited series matrices (log2, quantile-normalised) were used, tumours only. Each gene was represented by its highest-mean probe among those rated Perfect or Good. GSE54460 values were log2(FPKM + 1). In GSE54460, each library column was linked to its patient through the external ID in the FPKM file’s header. This ID agreed with GEO for all 94 columns that GEO names, and it linked the 12 others. GSE116918 values were used as deposited, taking for each gene the highest-mean probe set among those that map to that gene alone. In each cohort every signature gene was standardised across the eligible tumours, and the score was computed with the frozen coefficients. A missing probe value counted as the cohort mean (z = 0); no signature probe had one. The score was declared not computable in a cohort if the missing genes carried more than 20% of the summed absolute coefficients. The score was rescaled to SD 1 within each cohort, so hazard ratios are per SD. Within-cohort standardisation removes differences of platform scale, but also differences in case mix between cohorts. The analyses therefore rest on relative measures, hazard ratios and C-indices, and absolute calibration across cohorts is not claimed. The model was not refitted or recalibrated in any cohort; within-cohort standardisation, fixed in the plan, only rescaled it.

### Clinical variables and comparators

ISUP grade group was derived from the primary and secondary Gleason patterns and grouped as 1–2, 3 and 4–5 [36]. Pathological T stage was grouped as pT2, pT3a and pT3b–4. Stage was set missing for Tx, T0, an unsplit “pT3” (GSE54460, 2 patients) and “pT1C” (GSE54460, 14 patients), which is a clinical stage. Grade, stage and margin were taken as reported by each study’s pathologists, without central review. The clinical model contained grade group, pathological T stage, surgical margin and log2 PSA at diagnosis. In TCGA-PRAD, where PSA was recorded for only 150 of the 422 evaluable patients, development comparisons used the clinical model without PSA.

CAPRA-S points were taken from Table 1 of the original paper [3]. Points were given for PSA (0 to 3), Gleason (0 to 3), positive margin (2), seminal-vesicle invasion (2), extracapsular extension (1) and lymph-node invasion (1). Extension was coded from pT3a and higher, seminal-vesicle invasion from pT3b and higher; Nx counted as node-negative, as the paper does for patients without lymphadenectomy. GSE54460 records no nodal status, so its CAPRA-S omits lymph-node invasion. GSE70768’s recorded extension field disagrees with its pT stage in 38 of 111 patients, so pT stage was used and the field only in a sensitivity analysis. CAPRA-S was not computed for the biopsy cohort GSE116918. The cell-cycle progression (CCP) score was the mean within-cohort z-score of the 31 genes listed in Table 1 of Cuzick et al. (2011), rescaled to SD 1, using the signature’s probe rules. It used 29 genes in the HumanHT-12 cohorts (BUB1B and SKA1 lack a Perfect or Good probe) and in GSE116918, and 31 in GSE54460. It approximates the commercial assay, which normalises the CCP genes to housekeeping genes by qPCR, and is not presented as equivalent to it.

**Table 1.** Patients in the development, validation and exploratory cohorts (survival sets).

| **Characteristic** | **TCGA-PRAD** | **GSE70768** | **GSE70769** | **GSE54460** | **GSE116918** |
|---|---|---|---|---|---|
| Patients (survival set) | 422 | 111 | 92 | 91 | 248 |
| Role | Development | Validation (primary) | Validation (primary) | Validation (primary) | Exploratory |
| Tissue; platform | Prostatectomy, fresh frozen; RNA-seq | Prostatectomy, fresh frozen; Illumina HT-12 | Prostatectomy; Illumina HT-12 | Prostatectomy, FFPE; RNA-seq | Biopsy, FFPE, radiotherapy; Almac array |
| Age, years: median (IQR) | 62 (56–66) | 62 (56–65) | – | – | 68 (63–72) |
| Age missing | 0 | 0 | 92 | 91 | 0 |
| PSA, ng/mL: median (IQR) | 7.4 (5.2–11.6) | 7.8 (6.0–10.0) | 7.9 (5.9–11.1) | 7.2 (5.4–12.6) | 17.9 (11.0–27.4) |
| PSA missing | 272 | 1 | 2 | 3 | 0 |
| ISUP grade group 1–2 | 157 (37%) | 81 (73%) | 56 (62%) | 61 (67%) | – |
| ISUP grade group 3 | 84 (20%) | 21 (19%) | 19 (21%) | 19 (21%) | – |
| ISUP grade group 4–5 | 181 (43%) | 9 (8%) | 15 (17%) | 11 (12%) | – |
| Grade group missing | 0 | 0 | 2 | 0 | not used |
| Pathological T stage pT2 | 151 (36%) | 34 (31%) | 47 (53%) | 64 (83%) | – |
| Pathological T stage pT3a | 137 (33%) | 67 (60%) | 27 (30%) | 6 (8%) | – |
| Pathological T stage pT3b–4 | 129 (31%) | 10 (9%) | 15 (17%) | 7 (9%) | – |
| Pathological T stage missing | 5 | 0 | 3 | 14 | not applicable |
| Positive surgical margin | 132 (33%) | 26 (23%) | 42 (46%) | 32 (37%) | not applicable |
| Margin missing | 22 | 0 | 0 | 5 | – |
| Follow-up, months: median (reverse Kaplan–Meier) | 18 | 36 | 80 | 77 | 89 |
| BCR events | 51 (12%) | 19 (17%) | 45 (49%) | 40 (44%) | 56 (23%) |

Survival sets are the patients analysed for BCR. Follow-up is the median by the reverse Kaplan–Meier method. –, not recorded; not used, recorded without the primary and secondary Gleason patterns that grade group needs (GSE116918 biopsies give the Gleason score only); not applicable, no prostatectomy specimen. FFPE, formalin-fixed, paraffin-embedded; IQR, interquartile range; ISUP, International Society of Urological Pathology; PSA, prostate-specific antigen.

### Statistical analysis of validation

The primary test pooled GSE70768, GSE70769 and GSE54460 in a Cox model stratified by cohort. A likelihood-ratio test compared the clinical model with and without the score; the hypothesis was supported if p < 0.05 and the hazard ratio exceeded 1. At the planning stage, about 112 pooled events and a correlation (R² 0.3) between score and clinical covariates gave a power of 0.85 for a hazard ratio of 1.4 per SD. Secondary analyses, in each cohort and pooled, estimated the hazard ratio per SD unadjusted and adjusted for CAPRA-S or for the CCP score. The CCP score was also added to the signature score, so that each direction of added value was tested. Discrimination was measured by Harrell’s C and, per cohort, by Uno’s C, truncated at 60 months or at the last time with 20 patients at risk [37]. The score’s relation to grade group, pathological stage, margin, PSA and age was described in each cohort by Spearman’s rank correlation.

Intervals for C were percentile intervals from 1,000 bootstrap resamples within each cohort, with combined models refitted in each resample. Time-dependent AUCs were estimated at 36 and 60 months where at least 10 events preceded the horizon and at least 20 patients remained at risk [38]. Gains in C and AUC are described with intervals but not tested; inference on added value rests on the likelihood-ratio tests. The calibration slope was the Cox coefficient of the unscaled score in each cohort. The slope in the development data is expected to exceed 1, because the elastic net shrinks coefficients. The reference for new patients is therefore the out-of-fold slope from nested cross-validation, and the score’s SD in each cohort is reported beside it, since slopes depend on the score’s spread. Kaplan–Meier curves split at each cohort’s median score are shown for display, with log-rank tests; all other analyses use the continuous score. Heterogeneity was assessed by a cohort-by-score interaction and by I². As a sensitivity analysis, per-cohort log hazard ratios were pooled by fixed-effect and random-effects meta-analysis, the latter by restricted maximum likelihood with the Hartung–Knapp adjustment [39, 40].

### Robustness, sensitivity and exploratory analyses

ESTIMATE stromal and immune scores, standardised within cohort, were added to the primary model and to CAPRA-S in each cohort. In GSE70768, the pathologist’s tumour percentage and age were each added to CAPRA-S; GSE70769 records 70% tumour for every sample, and no other primary cohort records age. A coding sensitivity analysis treated GSE54460’s pT1C as pT2 and its unsplit pT3 as pT3a. Proportional hazards were checked by Schoenfeld residuals [41]. Because the score’s test gave p = 0.025, its hazard ratio was estimated separately before and after 36 months, a cut fixed before the split results were seen. *ERG* status was examined in GSE70768 (fusion against none; five patients of unknown status excluded). In TCGA-PRAD the frozen score was examined, as apparent estimates, stratified by tissue source site (31 sites), excluding 24 patients with another malignancy, censored at last contact, with the progression-free interval as endpoint, and adjusted for grade group, pT and margin.

Decision curves for 3-year BCR were drawn in GSE70768 and GSE70769, comparing the clinical model with and without the score, refitted within each cohort [42]. Net benefit used the Kaplan–Meier risk above each threshold from 5% to 50%. GSE54460 was excluded because its enrichment for recurrence distorts absolute risk; GSE70769, selected for a 50% relapse rate, shares this caveat. In GSE116918 the signature and the CCP score were related to BCR and to metastasis-free survival. *TROAP* was analysed alone in each cohort, and added to the clinical model, to the clinical model and score, and to the CCP score in the pooled primary cohorts. No method addressed model fairness. Race was not part of the TCGA-PRAD clinical table assembled for this study, and among the validation cohorts only GSE54460 records it, so performance by race was not assessed. Because the primary test passed, the plan called for a functional description of the signature genes. Each gene’s function was summarised from its UniProt entry and Gene Ontology annotations, with the strength of the evidence (S2 Table); no enrichment test was run on 16 genes. Each model used complete cases, and the numbers excluded are reported. The primary hypothesis is a single test; secondary analyses are reported with effect sizes and 95% intervals and read as supportive. Discovery analyses control the FDR within each analysis.

### Departures from the analysis plan

Each departure below was recorded in the decision log when it was made, with its reason. Within each bootstrap resample, penalties came from 5 rather than 100 repetitions of cross-validation, for computational reasons. The resamples then chose sparser models than the final ones, so the optimism-corrected C-indices are upper estimates. Two settings the plan did not specify were fixed before fitting: the penalty grid, with its 5% floor, and Efron’s method for ties. The CCP gene list and the CAPRA-S points were read from the original papers after the primary result was known, but before any benchmark analysis was run. The 36-month cut for the time-split hazard ratios was chosen after the score’s Schoenfeld test was seen and before the split was computed.

One analysis was added that the plan did not specify: both scores together in the clinical model (pooled). Its CCP-score direction was added after the signature’s direction had been seen, so that both are reported. In GSE69223 the submitters’ processed values replaced re-processing from raw files, because one raw file is truncated. Probe sets were averaged per gene, since the highest-mean rule cannot be applied once each probe is median-centred. After the replication results, JetSet’s best probe per gene was examined; it gave no clear gain, and the pre-specified rule was kept. *TROAP* had been examined before the plan was written, so every *TROAP* result is exploratory. The nested cross-validation described above was added after the bootstrap resamples were found to choose sparser models than the final one; it is post hoc and reported as such, as is its use as the reference for the external calibration slopes. One descriptive table was added at the reporting check, after the results were known: the score’s correlation with the clinical variables in each cohort (S3 Table), which uses no outcome data.

### Software and reproducibility

Analyses ran in R 4.5.2 with TCGAbiolinks 2.38.0, DESeq2 1.50.2, edgeR 4.8.2, limma 3.66.0, illuminaHumanv4.db 1.26.0, GEOquery 2.78.0, glmnet 5.1, survival 3.8-12, timeROC 0.4.1, metafor 5.2-1, fgsea 1.36.2, msigdbr 26.1.1 (MSigDB 2026.1.Hs) and tidyestimate 1.1.1. Every script records its session information and writes a report of its run. The scripts, the analysis plan, the decision log and all result files are kept in one Git repository, with the frozen models under the tag model-frozen-v1. The code is archived on Zenodo (doi: 10.5281/zenodo.25655649), with a README that gives the steps to rerun the whole pipeline from the raw public inputs; the independent rerun that the analysis plan scheduled before submission (Section 17) had not been completed at the time of submission.

### Use of artificial intelligence tools

A large language model (Claude, Anthropic) assisted with this study. It wrote the R analysis scripts to the specification of the statistical analysis plan, drafted the analysis plan for the authors’ approval, drafted the manuscript text, figure legends and supporting information from the result files, and checked each number in the draft against those files. It did not generate, alter or impute any data. Each script was run by the first author on the full data; the scripts include built-in checks of their inputs and outputs (file checksums, sample and event counts) and write a report of each run, which the first author reviewed before the results were committed to version control. The analysis code, the analysis plan, the manuscript text and the figures were therefore affected by the tool’s use. The authors reviewed and revised the text and take responsibility for the whole article.

## Results

### Cohorts

The development cohort held 422 BCR-evaluable patients with 51 events (12%), from an analysis cohort of 495 (Fig 1; Table 1). Median follow-up was 18.0 months (IQR 7.5–32.9). BCR-free survival was 80.3% at 3 years (95% CI 74.7–86.4) and 74.1% at 5 years (66.5– 82.6), with 79 and 26 patients still at risk. TCGA-PRAD patients had higher-grade disease than the validation cohorts. ISUP grade group 4–5 accounted for 43% of TCGA patients, against 8% (GSE70768), 17% (GSE70769) and 12% (GSE54460). PSA at diagnosis was recorded for 150 of the 422 TCGA patients (36%) and for nearly all validation patients. The three primary validation cohorts held 294 patients with 104 events. Event rates were 17% in GSE70768 (19 of 111), 49% in GSE70769 (45 of 92) and 44% in GSE54460 (40 of 91), and median follow-up was 36, 80 and 77 months. GSE70769 was selected by its investigators for a 50% relapse rate [21], and the high event rate of GSE54460 suggests enrichment for recurrence there too. The exploratory biopsy cohort GSE116918 held 248 patients with 56 BCR events and 22 metastases (median follow-up 89 months).

**Fig 1.**
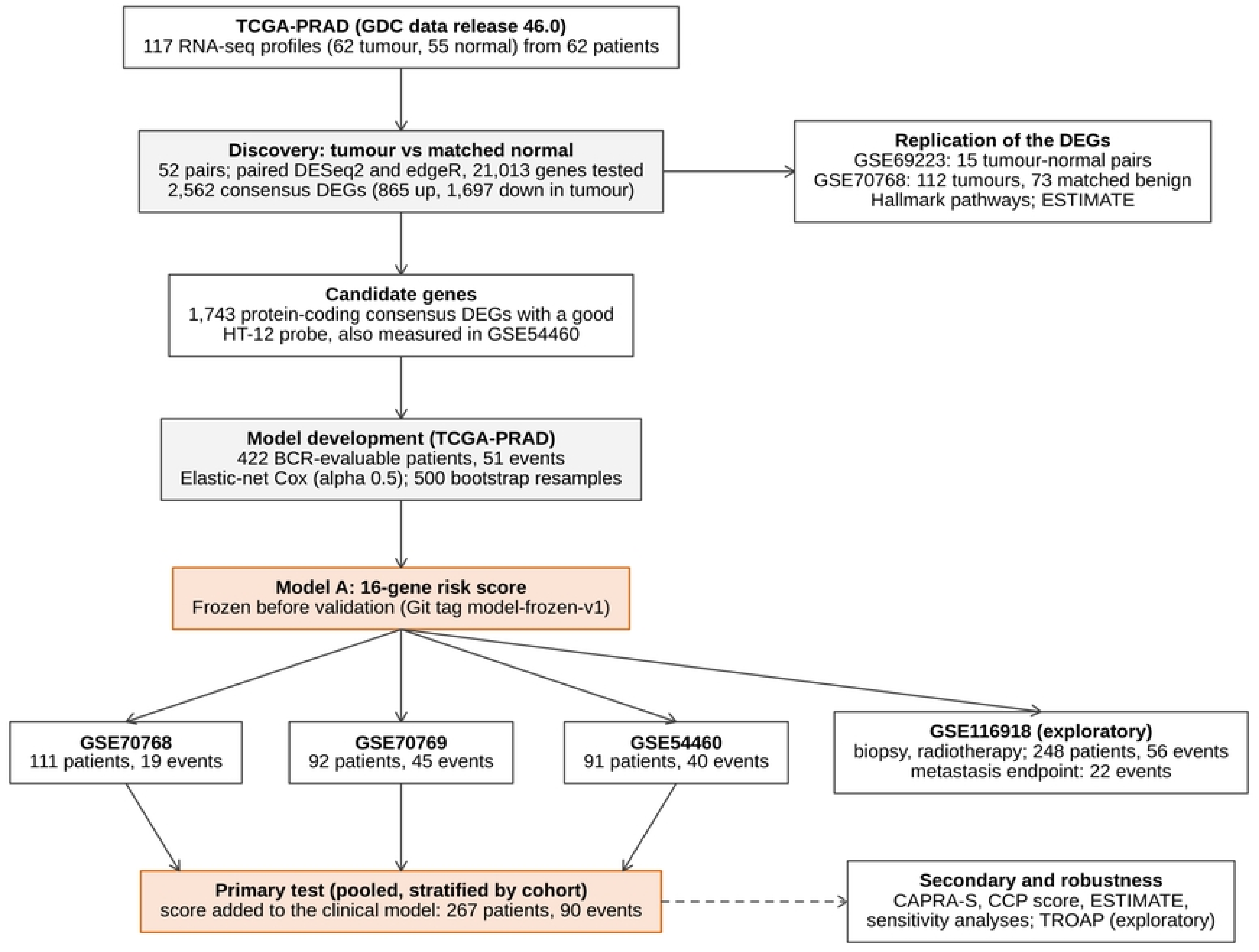
**Study design and patient flow.** Tumour-versus-normal differential expression in TCGA-PRAD gave 2,562 consensus genes (FDR < 0.05 and an absolute log2 fold change of at least 1 in both DESeq2 and edgeR, in the same direction), whose replication was tested in two independent cohorts. The 1,743 protein-coding consensus genes with a good-quality HT-12 probe that are also measured in GSE54460 entered an elastic-net Cox model for biochemical recurrence (BCR) in 422 patients (51 events). The 16-gene Model A score was frozen and tagged in Git before any validation cohort was scored, then tested in three prostatectomy cohorts (primary test pooled, Cox regression stratified by cohort) and in one biopsy cohort treated with radiotherapy (exploratory). DEG, differentially expressed gene.

### Tumour-versus-normal expression and its replication

In the 52 TCGA-PRAD tumour–normal pairs, 2,562 of 21,013 tested genes were consensus DEGs: 865 higher and 1,697 lower in tumour (Fig 2a). DESeq2 and edgeR passed 2,672 and 2,607 genes, and their fold changes agreed closely (Spearman ρ 0.997). All ten positive-control markers changed in the expected direction, and nine were consensus DEGs; *MSMB* fell short (log2 fold change -0.69, FDR 0.075; S4 Table). Consensus DEGs replicated far more often than genes not differentially expressed in TCGA (Fig 2b–c; S5 Table). In GSE69223, 831 of 1,968 measurable consensus DEGs (42%) replicated, against 314 of 5,716 background genes (5%): odds ratio 12.6 (95% CI 10.9–14.6). In GSE70768, 1,220 of 1,820 (67%) replicated, against 1,273 of 5,333 (24%): odds ratio 6.5 (5.8–7.3; both p < 0.0001). Only 3 and 31 consensus DEGs were significant in the opposite direction. Of the 1,723 genes measurable in both cohorts, 616 (36%) replicated in both and 1,305 (76%) in at least one. The odds ratio is the fairer comparison between cohorts, because GSE70768’s larger sample makes more genes significant, including background genes.

**Fig 2.**
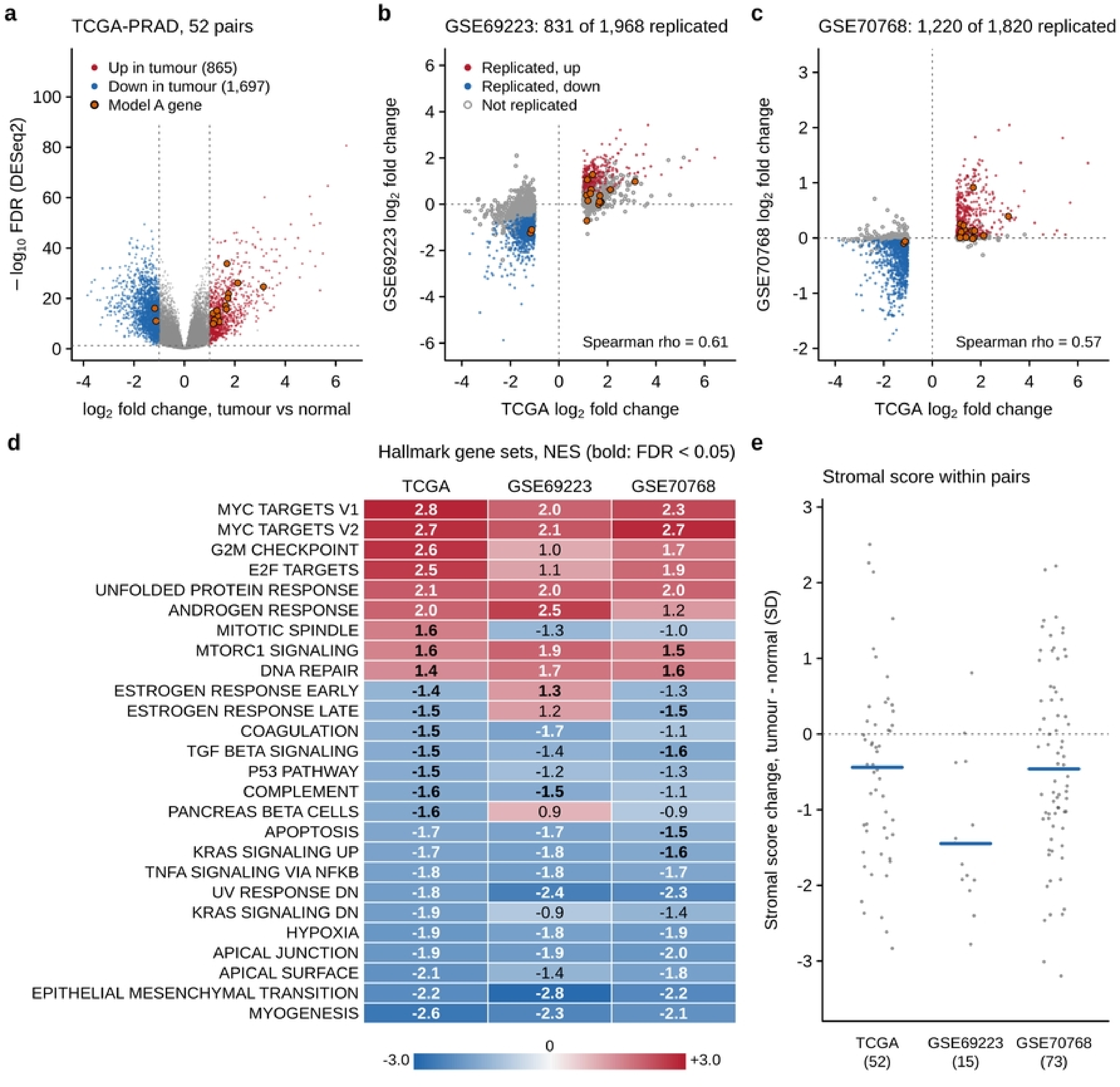
**Discovery and replication of tumour-versus-normal expression.** a, TCGA-PRAD paired analysis of 52 tumour–normal pairs; coloured points are consensus DEGs, orange points the 16 Model A genes; dotted lines mark an absolute log2 fold change of 1 and an FDR of 0.05. b, c, Fold changes of the consensus DEGs measurable in GSE69223 (15 pairs, paired limma; 1,968 genes) and GSE70768 (112 tumours and 73 matched benign samples, limma with patient blocking; 1,820 genes); filled points replicated (FDR < 0.05, same direction as TCGA). Array fold changes are compressed relative to RNA-seq. d, Normalised enrichment scores (pre-ranked GSEA, fgsea) in all three cohorts, of the 26 Hallmark sets with the largest absolute TCGA score among the 29 enriched in TCGA (FDR < 0.05; all sets in S6 Table); positive values are higher in tumour. e, Within-pair change in ESTIMATE stromal score, in standard deviations of each cohort’s scores; bars are medians.

Twenty-nine of the 50 Hallmark gene sets were enriched in TCGA (FDR < 0.05; 10 up, 19 down). Eighteen replicated in GSE69223, 19 in GSE70768 and 14 in both, and normalised enrichment scores correlated with TCGA’s (ρ 0.73 and 0.87; Fig 2d; S6 Table). MYC targets were enriched in tumour in all three cohorts, and myogenesis and epithelial–mesenchymal transition were depleted in all three. Proliferation sets were enriched in TCGA and GSE70768 but not significantly in the 15-pair GSE69223. Normalised enrichment scores in TCGA, GSE69223 and GSE70768 were 2.49, 1.14 (FDR 0.15) and 1.90 for E2F targets, and 2.64, 1.04 (FDR 0.36) and 1.70 for the G2M checkpoint. Androgen response was enriched in TCGA and GSE69223 (1.97 and 2.46), not significantly in GSE70768 (1.22, FDR 0.20). The depleted stromal and smooth-muscle sets went with lower stromal content in tumour (S1 Fig). The ESTIMATE stromal score was lower in tumour than in paired normal tissue in all three cohorts. The median within-pair differences were -231 in TCGA (35 of 52 pairs lower; adjusted p = 0.0097), -2,325 in GSE69223 (13 of 15; p = 0.0037) and -151 in GSE70768 (46 of 73; p = 0.030). The immune score was lower in tumour in TCGA (-178; p = 0.038) and GSE69223 (-2,421; p = 0.038), but not in GSE70768 (-29; p = 0.53). These shifts in composition, rather than tumour-intrinsic programmes, are a likely source of the depleted stromal sets.

### Signature development and internal validation

Model A kept 16 of 1,743 candidate genes, with an apparent C of 0.737 (95% CI 0.665– 0.809) and an optimism-corrected C of 0.667 (Fig 3; S7 Table). In all 100 cross-validation repeats lambda.1se fell at the top of the grid, where no gene is selected (S2 Fig). The plan’s fallback, the median lambda.min (0.0956), was therefore used; the cross-validated optimum never reached the lower end of the grid. Thirteen genes carry positive coefficients and three negative ones (*SLC38A5*, *TACR2* and *C2*). *B4GALNT4* has the largest weight, followed by *ASPN*, *TTK*, *IQGAP3* and *PLK1*. Nine are cell-cycle or mitotic genes (*TTK*, *IQGAP3*, *PLK1*, *MKI67*, *CENPF*, *KIF18B*, *ASPM*, *BUB1* and *SHCBP1*), and three (*ASPM*, *PLK1*, *CENPF*) are among the 31 CCP genes. Of the other seven, *ASPN* and *COL10A1* encode extracellular-matrix proteins, *B4GALNT4* a Golgi glycosyltransferase, *SLC38A5* an amino acid transporter, *TACR2* a neuropeptide receptor, *C2* a complement component and *TMEM132A* a little-characterised membrane protein. Each gene’s function is summarised from UniProt [43] and the Gene Ontology [44] in S2 Table; for *IQGAP3*, a role in cell division is inferred from related proteins rather than shown experimentally. All 16 genes were measured in the three primary validation cohorts and 13 in GSE116918, where the three missing genes carry 2.8% of the summed absolute coefficients. All 16 are consensus DEGs; 14 are higher and *SLC38A5* and *TACR2* lower in tumour, and 11 replicated in GSE70768 and 3 in GSE69223 (S7 Table).

**Fig 3.**
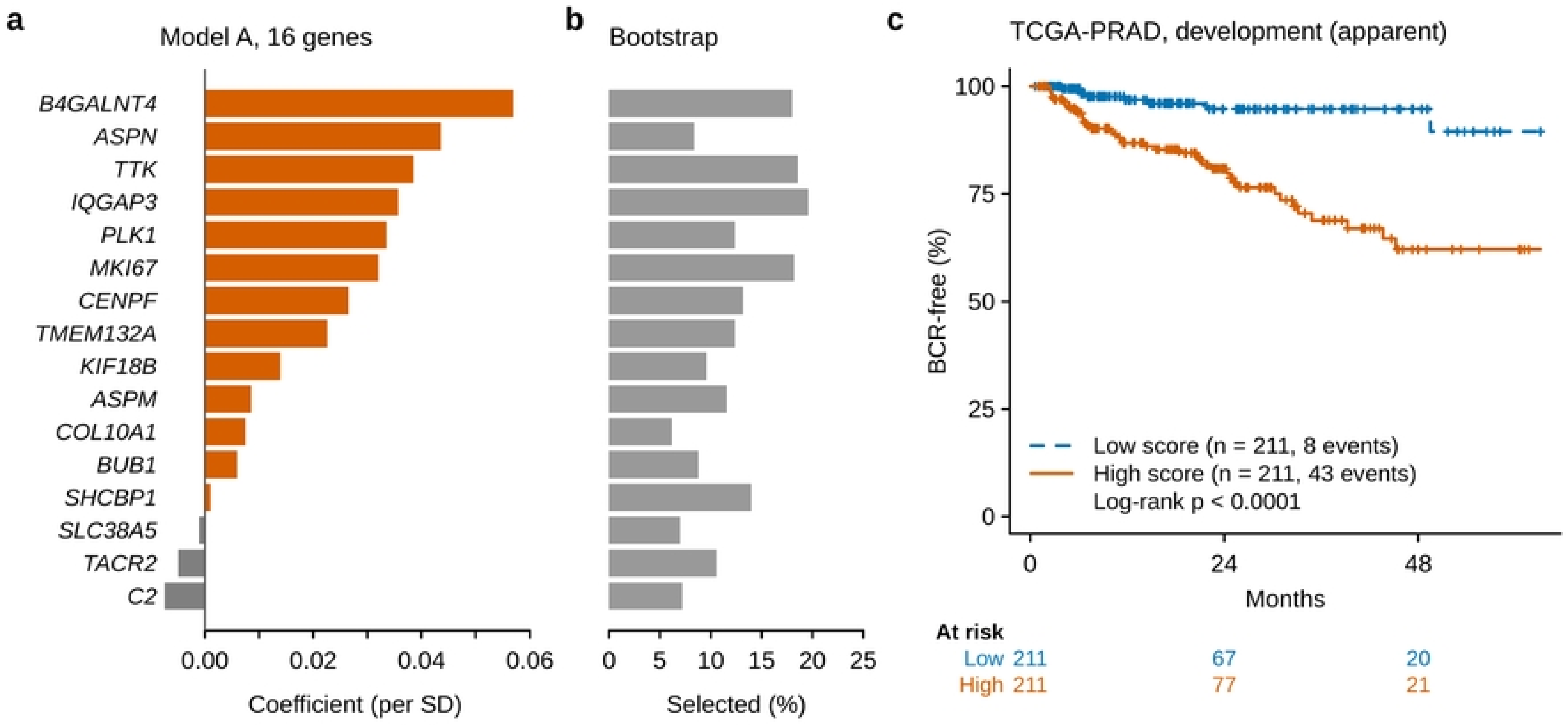
**Development of the Model A score in TCGA-PRAD.** a, Elastic-net Cox coefficients (alpha 0.5, penalty 0.0956) of the 16 genes, per SD of standardised expression. b, Share of 500 bootstrap resamples, each repeating the whole procedure, in which each gene was selected. c, BCR-free survival by the score split at its median in the development cohort (422 patients, 51 events), shown until fewer than 10 patients remained at risk in either group.

These curves show apparent performance: the optimism-corrected Harrell’s C was 0.667 (apparent 0.737), and nested cross-validation (post hoc) gave a median out-of-fold C of 0.608 (S8 Table).

The bootstrap optimism was 0.070 over 500 resamples. Resample models were sparser than the final model: a median of 4 genes (IQR 2–7; maximum 51), with no gene kept in 53 resamples. Leaving out these empty resamples, the corrected C would be 0.659. Because optimism grows with model size, both figures are upper estimates of the C expected in new patients. No gene was selected in more than 19.6% of resamples (*IQGAP3*), and 387 genes were selected at least once. The selected set is thus one of many that carry similar information, and the individual genes should not be read as uniquely prognostic.

Nested cross-validation (post hoc) put discrimination in new TCGA-PRAD patients below the bootstrap’s estimate (S8 Table). Over 10 repeats of 5-fold nested cross-validation, Harrell’s C of the pooled out-of-fold score had a median of 0.608 (range 0.578 to 0.650), against the bootstrap’s 0.667; the mean C within the 50 held-out folds was 0.607. The out-of-fold score’s hazard ratio per SD had a median of 1.35 (range 1.31 to 1.51), and its calibration slope a median of 0.90 (range 0.46 to 1.61). The outer models kept a median of 12 genes (IQR 9–18; range 2–39), none was empty, and 46 of the 50 used the lambda.min fallback, as the final model did. Selection was steadier than in the sparser bootstrap models: ten genes were kept in at least 40% of outer models, all of them in the frozen signature (*B4GALNT4* 74%, *ASPN* and *TTK* 58%, *PLK1* 50%), and every one of the 16 frozen genes was kept in 20% to 74% (S9 Table). Of the 113 genes kept at least once, 37 were kept only once; the most frequent genes outside the signature were *EGF* (36%), *NUP210* (32%) and *STEAP1* (30%).

Model B kept 13 of its 5,000 candidates (penalty 0.109; lambda.1se kept no gene in 99 of 100 repeats). Its apparent C was 0.760 (0.693–0.828) and its corrected C 0.678 after an optimism of 0.082 over 200 resamples (0.674 without the 9 empty resamples). Six genes are shared with Model A (*TTK*, *IQGAP3*, *PLK1*, *MKI67*, *CENPF* and *ASPM*), and the two scores correlate closely in TCGA (r = 0.84). With α = 0.2 Model A kept 34 genes (apparent C 0.754), and with α = 0.8 it kept 8 (0.737). In TCGA-PRAD the frozen score’s apparent hazard ratio was 2.25 per SD (1.70–2.97), and 1.64 (1.16–2.30; p = 0.0037) adjusted for grade group, pT and margin (395 patients, 50 events).

### External validation: the primary test

The frozen score improved the clinical model in the pooled primary cohorts, so the primary hypothesis was supported (Table 2a; Table 2b). With 267 patients and 90 events, adding the score gave a likelihood-ratio χ² of 15.25 (1 df; p < 0.0001) and an adjusted hazard ratio of 1.61 per SD (95% CI 1.27–2.03). Harrell’s C rose from 0.751 to 0.766 in the same patients. The score’s effect did not differ detectably between cohorts (cohort-by-score interaction p = 0.13). The stop rule was not triggered. Complete cases kept 90 of the 104 events in the survival sets. Fourteen were lost to missing grade, stage, margin or PSA, 12 of them in GSE54460, fewer than the 112 events assumed in the power calculation. In the same model, grade group 3 and 4–5, pT3b–4, a positive margin and PSA each carried independent risk (Table 2a).

**Table 2.** Primary validation model and added value of the score, three primary cohorts pooled.

| a |  |  |  |  |
| **Term** | **HR** | **95% CI** | **p** |  |
|---|---|---|---|---|
| Grade group 3 (vs 1–2) | 2.31 | 1.39–3.83 | 0.0012 |  |
| Grade group 4–5 (vs 1–2) | 2.47 | 1.32–4.61 | 0.0045 |  |
| pT3a (vs pT2) | 1.46 | 0.83–2.57 | 0.19 |  |
| pT3b–4 (vs pT2) | 2.71 | 1.46–5.05 | 0.0016 |  |
| Positive margin | 1.77 | 1.12–2.79 | 0.014 |  |
| PSA, per doubling | 1.39 | 1.07–1.81 | 0.015 |  |
| Model A score, per SD | 1.61 | 1.27–2.03 | < 0.0001 |  |
| b |  |  |  |  |
| **Comparison** | **Patients/events** | **HR per SD (95% CI)** | **LR χ<sup>2</sup>** | **p** |
| Model A score added to the clinical model (primary test) | 267/90 | 1.61 (1.27–2.03) | 15.25 | < 0.0001 |
| Model B score added to the clinical model (pre-specified secondary model, no tumour-versus-normal filter) | 267/90 | 1.84 (1.47–2.30) | 28.39 | < 0.0001 |
| Model A score added to CAPRA-S | 267/90 | 1.65 (1.33–2.06) | 18.81 | < 0.0001 |
| Model A score added to the CCP score | 294/104 | 1.48 (1.12–1.96) | 7.03 | 0.0080 |
| CCP score added to the Model A score | 294/104 | 0.93 (0.73–1.18) | 0.32 | 0.57 |
| Model A score added to the clinical model and the CCP score (additional) | 267/90 | 1.22 (0.90–1.65) | 1.60 | 0.21 |
| CCP score added to the clinical model and the Model A score (additional) | 267/90 | 1.51 (1.15–1.99) | 8.00 | 0.0047 |

a, Cox regression stratified by cohort in GSE70768, GSE70769 and GSE54460 pooled

Unadjusted, the score’s hazard ratio per SD was 2.12 (1.38–3.27) in GSE70768, 1.60 (1.21–2.12) in GSE70769 and 1.23 (1.01–1.49) in GSE54460 (Fig 4; S10 Table). Its C-index was 0.709, 0.627 and 0.686. Splitting each cohort at its median score separated the Kaplan–Meier curves less clearly than the continuous score did (log-rank p = 0.10, 0.19 and 0.011). This loss of information is expected when a continuous score is dichotomised. The score correlated with grade group in every validation cohort (Spearman ρ 0.30 to 0.32) and less consistently with pathological stage (0.19 to 0.28), but not with surgical margin (0.00 to 0.11). Its correlation with PSA ranged from -0.01 to 0.28, and in the GSE116918 biopsies it correlated with the Gleason score (0.42). In TCGA-PRAD, where the model was fitted, the correlations were stronger: 0.52 with grade group and 0.47 with stage (S3 Table). Model B, the pre-specified comparison, gave a hazard ratio of 1.84 per SD (1.47–2.30; χ² 28.39) in the same pooled model, and Harrell’s C rose from 0.751 to 0.782. As planned, Model A remains the primary model; Model B’s larger effect is reported as the comparison and was no ground for switching.

**Fig 4.**
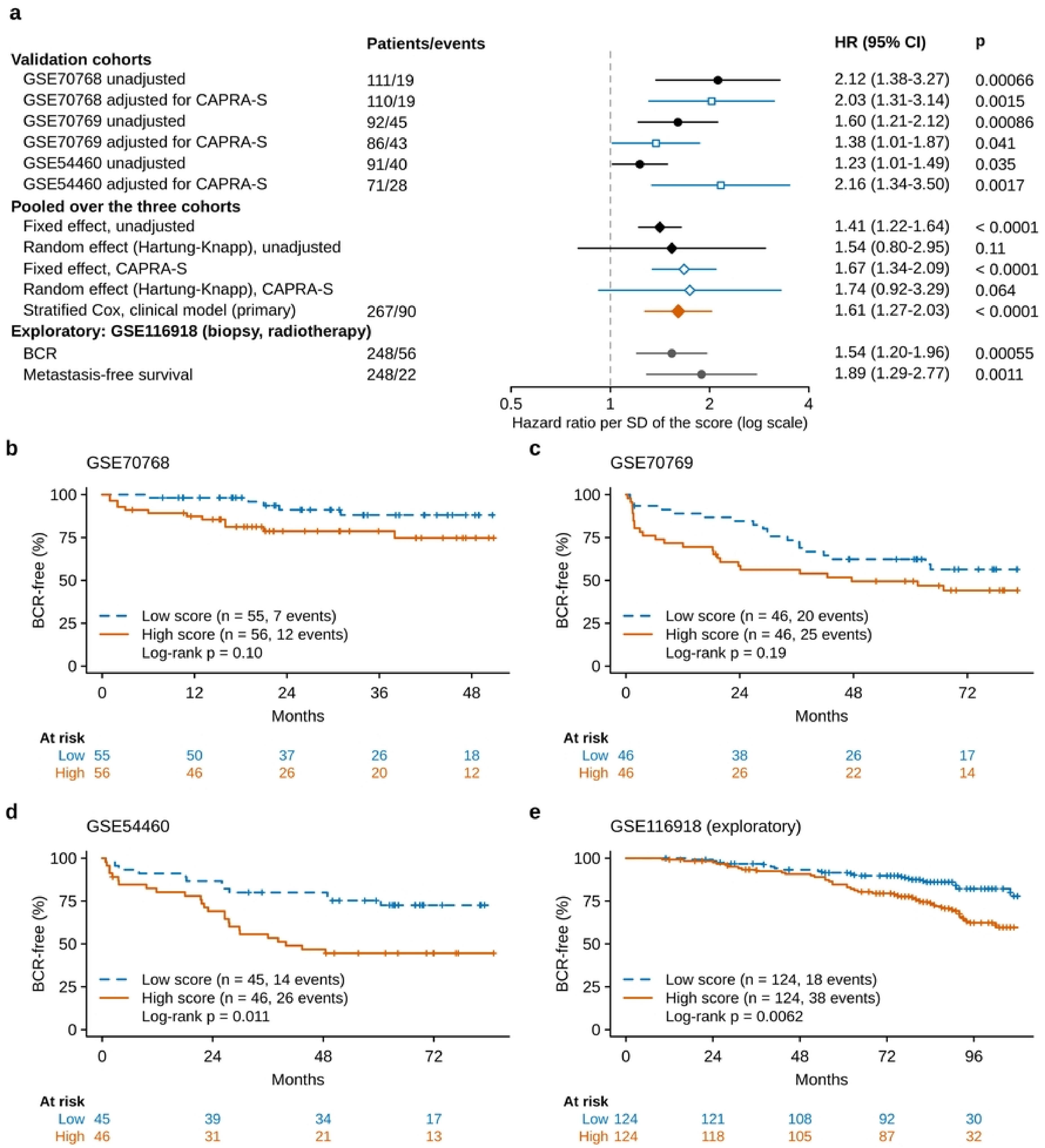
**External validation of the frozen Model A score.** a, Hazard ratios for BCR per SD of the score (rescaled within each cohort): per cohort, unadjusted and adjusted for CAPRA-S (GSE54460 without lymph-node invasion, which it does not record); pooled by fixed-effect and random-effects (REML, Hartung–Knapp) meta-analysis; and the pre-specified primary test, Cox regression stratified by cohort with ISUP grade group, pathological T stage, surgical margin and log2 PSA (267 patients, 90 events; p from the likelihood-ratio test). b–e, BCR-free survival by the score split at each cohort’s median (log-rank tests on all follow-up; curves shown until fewer than 10 patients remained at risk in either group). The median split is for display only: every test of the score in panel a uses it as a continuous variable. GSE116918 is a biopsy cohort treated with radiotherapy and is exploratory.

### Added value over CAPRA-S and the CCP score

The score added to CAPRA-S in the pooled cohorts: hazard ratio 1.65 per SD (1.33–2.06; χ² 18.81; p < 0.0001; Table 2b; Fig 5). The estimate was 1.65 under both CAPRA-S coding sensitivities (S11 Table). Adjusted for CAPRA-S within each cohort, it was 2.03 (1.31–3.14) in GSE70768, 1.38 (1.01–1.87) in GSE70769 and 2.16 (1.34–3.50) in GSE54460. Pooled Harrell’s C was 0.74 for CAPRA-S and 0.77 with the score added, a gain of 0.033 (95% CI 0.004–0.062; S12 and S13 Tables). Against the full clinical model the gain was 0.015 (-0.005 to 0.053). The score alone reached 0.67 and the CCP score alone 0.65. Within cohorts, the gains over CAPRA-S were 0.069, 0.020 and 0.027, each with an interval that included zero. Time-dependent AUCs moved in the same direction: at 60 months from 0.78 to 0.80 in GSE70769 and from 0.87 to 0.89 in GSE54460, and at 36 months from 0.66 to 0.71 in GSE70768 (S14 Table).

**Fig 5.**
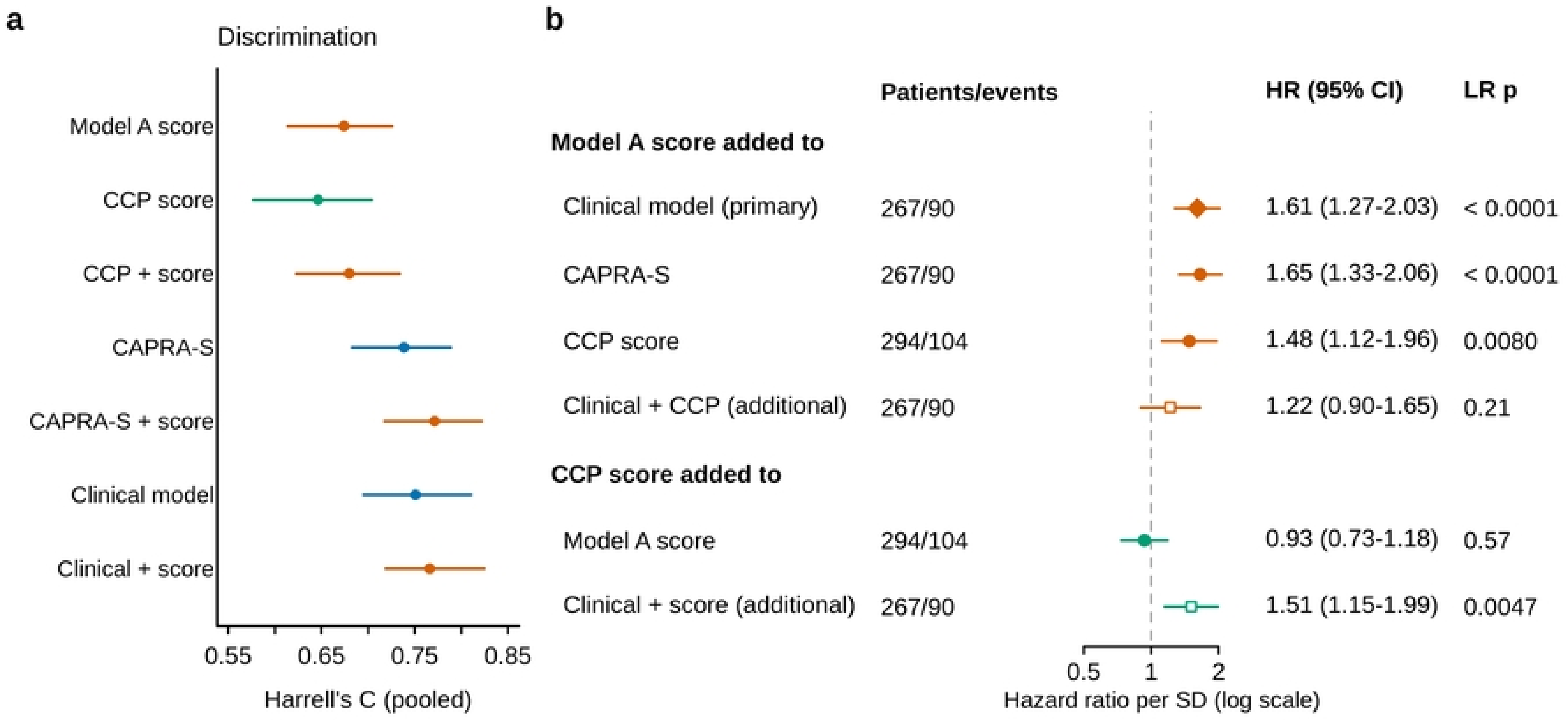
**Added value of the Model A score in the three validation cohorts pooled.** a, Harrell’s C with 1,000-sample bootstrap 95% intervals (resampled within cohort), each model refitted on complete cases; orange marks models that include the Model A score. b, Hazard ratio per SD for the Model A score or the CCP score added to another predictor, Cox regression stratified by cohort, with likelihood-ratio tests. The CCP score is the mean of the published cell-cycle progression genes measured in each cohort, an approximation of the commercial assay. Rows marked additional (open squares) were added after the pre-specified comparisons.

The score correlated with the CCP score (r = 0.58, 0.73 and 0.83 in the three primary cohorts; 0.70 in GSE116918). Compared alone, the score added to the CCP score (hazard ratio 1.48, 1.12–1.96; p = 0.0080; 294 patients, 104 events), whereas the CCP score did not add to the score (0.93, 0.73–1.18; p = 0.57). Once the clinical variables were included, the order reversed. In an additional analysis that was not pre-specified, with both scores in the clinical model, the signature’s hazard ratio was 1.22 (0.90–1.65; p = 0.21) and the CCP score’s 1.51 (1.15–1.99; p = 0.0047). The signature therefore adds to clinical variables and CAPRA-S, but not beyond a generic proliferation score combined with them.

The calibration slope of the unscaled score was 3.34 (2.20–4.49) in development (S15 Table), an apparent value that the elastic net’s shrinkage sets above 1; in held-out TCGA-PRAD patients, nested cross-validation gave a median of 0.90. In GSE54460, the only RNA-seq validation cohort, the slope was 0.96 (0.07–1.85), in line with that held-out value. It was 5.55 (2.36–8.74) in GSE70768, 3.04 (1.25–4.83) in GSE70769 and 2.99 (1.29–4.69) in GSE116918, but on these microarray platforms the unscaled score spread less (SD 0.136– 0.155, against 0.242 in TCGA-PRAD and 0.220 in GSE54460), so their slopes are not on the development scale. Per-cohort hazard ratios were heterogeneous unadjusted (I² 68%; Q test p = 0.045) and less so adjusted for CAPRA-S (I² 43%; p = 0.18). The fixed-effect estimates were 1.41 (1.22–1.64) and 1.67 (1.34–2.09). Random-effects estimates with the Hartung– Knapp adjustment were similar but, with three cohorts, imprecise: 1.54 (0.80–2.95) and 1.74 (0.92–3.29). In decision curves for 3-year BCR, adding the score changed net benefit little (S3 Fig). In GSE70768 (110 patients, 16 events by 3 years) the change ranged from -0.038 to 0.040 across thresholds of 5% to 50% and was positive at 20 of 46 thresholds. In GSE70769 (86 patients, 30 events) it ranged from -0.012 to 0.033, positive at 25 of 46.

### Robustness and sensitivity analyses

The pooled association withstood adjustment for tissue composition and a change of stage coding; within cohorts, the GSE70769 estimate lost precision (S11 Table). The score is not a measure of stromal or immune content: it correlated weakly with the ESTIMATE stromal score (r = -0.15, -0.08 and -0.16 in the primary cohorts; 0.09 in GSE116918) and immune score (-0.25, -0.25 and -0.11; 0.07). With both ESTIMATE scores added to the primary model, the score’s hazard ratio was 1.52 (1.19–1.93; p = 0.00077). Added to CAPRA-S and the ESTIMATE scores within cohorts, it was 1.68 (1.07–2.63) in GSE70768, 1.27 (0.92– 1.76) in GSE70769 and 1.87 (1.11–3.15) in GSE54460.

In GSE70768 the score kept its association after adjustment for CAPRA-S and the pathologist’s tumour percentage (1.99, 1.28–3.11) or age (2.03, 1.31–3.14). Treating GSE54460’s pT1C as pT2 and its unsplit pT3 as pT3a recovered 12 patients and 8 events, and the primary estimate was unchanged (1.62, 1.30–2.03; 279 patients, 98 events). The score’s effect was concentrated in the first 3 years. Its Schoenfeld test gave p = 0.025 (global test 0.15). Adjusted for the clinical model, the hazard ratio was 1.73 (1.35–2.21) up to 36 months (67 events) and 1.06 (0.61–1.85) afterwards (23 events), a difference with p = 0.11. In GSE70768 the hazard ratio was 3.43 (1.68–7.00) in *ERG* fusion-positive tumours (52 patients, 7 events) and 1.69 (0.94–3.04) in fusion-negative ones (54 patients, 12 events; interaction p = 0.11). Both subgroups are small. In TCGA-PRAD, the frozen score’s apparent association changed little under the plan’s sensitivity analyses. Its hazard ratio per SD was 2.08 (1.48–2.91) stratified by tissue source site and 2.17 (1.64–2.87) without the 24 patients with another malignancy. It was 2.36 (1.79–3.10) with censoring at last contact, and 2.06 (1.64–2.57) for the progression-free interval (418 patients, 85 events).

### Exploratory analyses

In diagnostic biopsies from patients treated with radiotherapy and androgen deprivation (GSE116918), the score was associated with BCR and with metastasis-free survival. For BCR the hazard ratio per SD was 1.54 (1.20–1.96; C 0.626; median-split log-rank p = 0.0062). For metastasis (22 events) it was 1.89 (1.29–2.77; S10 and S11 Tables). The CCP score gave similar estimates: 1.44 (1.16–1.79) for BCR and 1.64 (1.19–2.26) for metastasis. Neither score added significantly to the other for either endpoint; the score added to the CCP score gave 1.36 (0.95–1.93) for BCR and 1.65 (0.92–2.94) for metastasis. Model B could not be scored in this cohort, because genes carrying 53% of its weight were missing. *TROAP*, examined before the analysis plan, was associated with BCR on its own in TCGA-PRAD (hazard ratio per SD 1.70, 1.31–2.20) and GSE70768 (1.97, 1.41–2.76; Fig 6). It was not associated in GSE70769 (1.23, 0.95–1.60), GSE54460 (0.90, 0.64–1.28) or GSE116918 (1.08, 0.83–1.39). Adjusted for grade group, pT and margin in TCGA-PRAD, *TROAP*’s hazard ratio was 1.20 (0.89–1.61; p = 0.23). Pooled over the primary cohorts it added to the clinical model (1.28, 1.04–1.56; p = 0.034), but not to the clinical model with the score (1.08, 0.84–1.38; p = 0.56) or to the CCP score (1.01, 0.81–1.26; p = 0.92). *TROAP* correlated with the CCP score (r = 0.63, 0.69, 0.46 and 0.42 in the four validation cohorts) and with the signature score (r = 0.86 in TCGA-PRAD; 0.43, 0.54, 0.32 and 0.21 in validation). Its prognostic information is therefore largely shared with proliferation, and no independent role is supported by these data.

**Fig 6.**
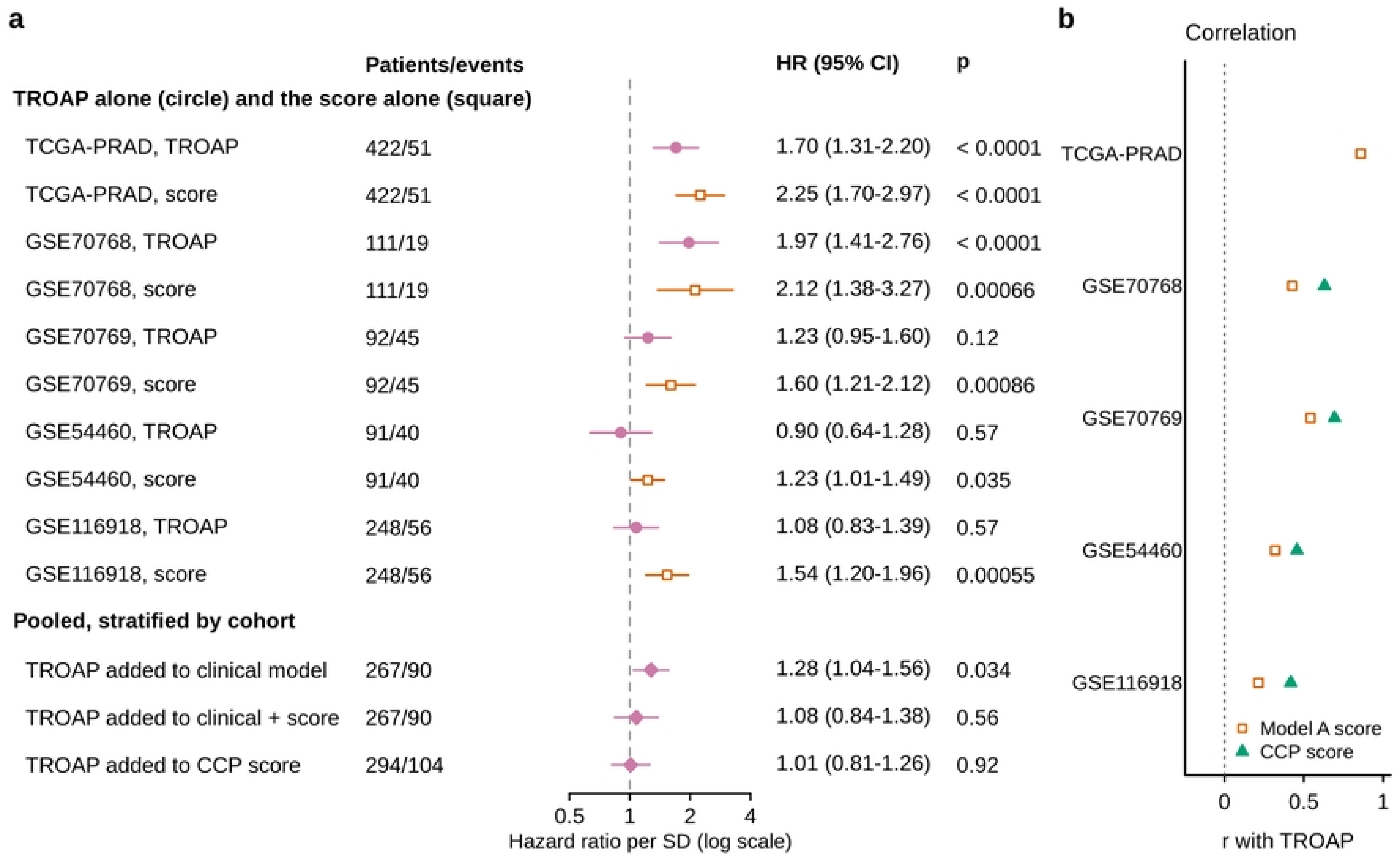
***TROAP*, an exploratory gene examined before the analysis plan was written.** a, Hazard ratios for BCR per SD of *TROAP* expression and of the Model A score in each cohort (TCGA-PRAD apparent), and *TROAP* added to other predictors in the three validation cohorts pooled (Cox regression stratified by cohort, likelihood-ratio tests). b, Pearson correlation of *TROAP* with the Model A score and with the CCP score in each cohort (the CCP score was not computed in TCGA-PRAD). These analyses are descriptive and not confirmatory.

## Discussion

### Principal findings

A 16-gene score, developed in TCGA-PRAD under a written plan and frozen before any validation outcome was linked, met its primary hypothesis in three independent prostatectomy cohorts. It added to grade group, pathological stage, surgical margin and PSA (hazard ratio 1.61 per SD) and to CAPRA-S (1.65 per SD), whose pooled Harrell’s C rose from 0.74 to 0.77 with the score added. The added information was modest and largely shared with proliferation. When the clinical variables and a proliferation score built from the CCP genes were in one model, an analysis not pre-specified, the CCP score kept independent information and the signature did not. Adding the signature also changed net benefit little in decision curves. In biopsies from men treated with radiotherapy, the score was associated with metastasis-free survival (hazard ratio 1.89 per SD), an endpoint closer to clinical harm than BCR. The CCP score gave a similar estimate, and neither added significantly to the other.

### Proliferation and what a new signature must add

The overlap with proliferation follows from the score’s content. Nine of its 16 genes are cell-cycle or mitotic genes, three of them CCP genes, and the score correlated with the CCP score at r = 0.58 to 0.83 in the primary cohorts. This pattern has been described before. In breast cancer, most random gene signatures predicted outcome, a proliferation metagene correlated with more than half of the transcriptome, and adjusting for that metagene removed most of the signatures’ prognostic association [11]. In prostate cancer, the CCP score, an average of 31 proliferation genes, predicted BCR independently of clinical variables [4] and added to CAPRA-S [5]. Our approximation of it kept independent information alongside the clinical variables (hazard ratio 1.51 per SD). Three further results point the same way. Gene selection was unstable: in the sparse bootstrap models no gene was kept more than 19.6% of the time and 387 genes were kept at least once, and in the richer models of the nested cross-validation 113 genes were kept at least once, although ten of the signature’s genes recurred in 40% or more. This is the pattern expected when many genes are weakly and similarly associated with outcome [45]. Model B, built without the tumour-versus-normal filter, shared six proliferation genes with Model A, correlated with it at r = 0.84 and performed at least as well (hazard ratio 1.84 per SD). *TROAP*, examined before the plan, did not add to the clinical model with the score, or to the CCP score. The tumour-versus-normal filter therefore narrowed the search without improving the result. Differential expression against benign tissue, however well it replicated, was no better a guide to prognostic genes than variance.

### Comparison with established tools

The ASCO guideline endorses tissue biomarkers only where the result is likely to change a clinical decision [8]. Our data do not show this for the score: its gain over the full clinical model was small (0.015 in pooled C), and decision curves showed little change in net benefit. Neither Decipher nor the Genomic Prostate Score, developed for early metastasis and for adverse pathology [6, 7], was computed here, so the score’s standing against them is unknown. Its comparison with the CCP score also rested on an approximation of that assay.

### Strengths and limitations

The main strengths lie in the design. A written plan fixed the endpoint, candidate genes, model, primary test and stop rule before fitting, and the model was frozen under a Git tag before any validation outcome was linked. Candidates were limited to genes measurable in all three primary validation cohorts, so the frozen model was applied there without dropping or reweighting genes. The bootstrap repeated the whole procedure, penalty selection included. Added value was tested in both directions against the CCP score, the tumour-versus-normal findings were tested against a background of genes not differentially expressed, and every departure from the plan was logged with its reason.

TCGA-PRAD is a weak cohort for developing a BCR model. Follow-up was short (median 18.0 months, 51 events), and times run from diagnosis rather than surgery. For prostate cancer, the TCGA clinical data resource recommends the progression-free and disease-free intervals and advises against overall or disease-specific survival, with only 10 deaths among 500 patients [20]. PSA was recorded for only 36% of TCGA patients, so development comparisons omitted it, and TCGA tumours were of higher grade than the validation tumours (grade group 4–5 in 43%, against 8% to 17%). With 51 events and 1,743 candidates, the one-standard-error rule kept no gene, and the plan’s fallback, a weaker penalty, was used.

The bootstrap’s optimism-corrected C of 0.667 is an upper estimate, because the resample models were sparser than the final one. Nested cross-validation, run post hoc, gave a median out-of-fold C of 0.608 (range 0.578 to 0.650). Its models were fitted to 80% of the patients, about 40 events each, so this estimate leans the other way, and discrimination in new patients like those in TCGA-PRAD probably lies between the two. The score alone reached a pooled C of 0.67 in the external cohorts, although C also depends on each cohort’s case mix and follow-up. The elastic net’s shrinkage appears to have been about right for RNA-seq data: the out-of-fold calibration slope had a median of 0.90 (range 0.46 to 1.61), and in GSE54460, the only external RNA-seq cohort, it was 0.96 (0.07–1.85). On the three microarray platforms the unscaled score spread less, so their larger slopes are not on the same scale, and absolute risks from the score would need recalibration on each platform.

The validation set was small. Complete cases held 90 events, fewer than the 112 assumed in planning and below the minimum of 100 events suggested for external validation [46]. The cohorts were also not entirely unseen: *TROAP* had been examined in GSE70768 and GSE70769 before the plan was written, although it is not in the signature and its analyses are reported as exploratory. The cohorts differed. BCR definitions varied slightly between studies, GSE70769 was selected for a 50% relapse rate, GSE54460 appears enriched for recurrence, and per-cohort hazard ratios were heterogeneous (I² 68% unadjusted). Selection on outcome distorts absolute risk, so the decision curves describe these cohorts rather than unselected patients. The primary analysis assumed a common effect; the random-effects intervals, with only three cohorts, included 1. Because the score was standardised within each cohort, the results are relative. They support hazard ratios and C-indices but not absolute risks, and a new patient cannot be scored without a reference distribution.

The effect was concentrated in the first 3 years (hazard ratio 1.73 per SD up to 36 months, 1.06 afterwards), although the difference was not significant (p = 0.11). A model trained on TCGA’s short follow-up may favour early recurrence, and later recurrence may need other markers. The CCP score was an approximation: 29 of its 31 genes in the HumanHT-12 cohorts, averaged as within-cohort z-scores rather than measured by qPCR against housekeeping genes. The commercial assay may perform differently, and the model with both scores, which carries the main negative finding, was not pre-specified. BCR is an intermediate endpoint whose link with survival depends on PSA doubling time and grade [2]. Metastasis was examined only in the exploratory radiotherapy cohort, with 22 events. None of the cohorts is from Africa, and performance was not compared across racial groups. TCGA samples come mainly from institutions in the United States, and too few come from Black patients to detect alterations specific to them at 10% frequency in prostate cancer [13]. Tumours from patients of African ancestry also differ in some clinically relevant alterations, among them more frequent MYC amplification in prostate cancer [47]. Whether this score, or the CCP score, transfers to African men is unknown.

### Implications

For research, a new expression signature for BCR should be tested as this one was: frozen before validation, scored without change in independent cohorts, and benchmarked against clinical variables and a proliferation score. Without the last benchmark, a signature dominated by proliferation genes can appear to carry new information when it does not. For practice, the score is not ready for use. A clinical version would need a locked assay for routine paraffin tissue, a fixed reference for absolute risk, comparison with established tests in the same patients, and evidence that it changes decisions. As it stands, scoring needs a bioinformatician to process expression data and standardise genes against a reference cohort. The more useful next step may be to test existing proliferation-based measures in African prostatectomy cohorts, none of which was available for this study, rather than to derive another signature from TCGA.

## Conclusions

A 16-gene expression score, developed in TCGA-PRAD under a written analysis plan and frozen before any validation data were analysed, predicted biochemical recurrence in three independent prostatectomy cohorts. It added prognostic information to grade group, pathological stage, surgical margin and PSA, and to CAPRA-S. Its information overlaps largely with that of a generic cell-cycle proliferation score. With the clinical variables in the model, the proliferation score kept independent information and the signature did not, and adding the signature changed net benefit little in decision curves. The score is best read as a reproducible, independently validated measure of proliferation-related risk rather than as a new clinical tool. Any clinical use would first need comparison with established genomic classifiers in prospective cohorts.

## Data Availability

All data used in this study are publicly available without restriction. TCGA-PRAD RNA-seq gene counts are available from the Genomic Data Commons (https://portal.gdc.cancer.gov project TCGA-PRAD, Data Release 46.0). Clinical and follow-up data are available from cBioPortal (https://www.cbioportal.org studies prad_tcga, prad_tcga_pub and prad_tcga_pan_can_atlas_2018), and the progression-free interval from the TCGA Pan-Cancer Clinical Data Resource (https://gdc.cancer.gov/about-data/publications/PanCan-Clinical-2018). The validation and replication series are available from the Gene Expression Omnibus (https://www.ncbi.nlm.nih.gov/geo/) under accessions GSE70768, GSE70769, GSE54460, GSE116918 and GSE69223. The analysis code, statistical analysis plan, decision log and frozen models are available from Zenodo (https://doi.org/10.5281/zenodo.25597760).

https://www.ncbi.nlm.nih.gov/geo/query/acc.cgi?acc=GSE69223

https://www.ncbi.nlm.nih.gov/geo/query/acc.cgi?acc=GSE116918

https://www.ncbi.nlm.nih.gov/geo/query/acc.cgi?acc=GSE54460

https://www.ncbi.nlm.nih.gov/geo/query/acc.cgi?acc=GSE70769

https://www.ncbi.nlm.nih.gov/geo/query/acc.cgi?acc=GSE70768

https://gdc.cancer.gov/about-data/publications/PanCan-Clinical-2018

https://www.cbioportal.org

https://portal.gdc.cancer.gov

https://doi.org/10.5281/zenodo.25597760

## Acknowledgments

The results presented here are based in part upon data generated by the TCGA Research Network (https://www.cancer.gov/tcga) and distributed through the Genomic Data Commons. The authors gratefully acknowledge the investigators who generated and publicly deposited the GSE70768, GSE70769, GSE54460, GSE116918 and GSE69223 datasets in the NCBI Gene Expression Omnibus, the cBioPortal for Cancer Genomics, and the University of Lagos for institutional support.

## Supporting information

**S1 Checklist. TRIPOD+AI checklist.** Location in this manuscript of each item of the TRIPOD+AI checklist for studies that develop or evaluate clinical prediction models.

**S2 Checklist. REMARK checklist.** Location in this manuscript of each item of the REMARK checklist for tumour-marker prognostic studies.

**S1 Appendix. Statistical analysis plan.** Version 1.0 of the plan, approved before the model was fitted, with its list of corrections to the earlier draft.

**S1 Table. Data files and checksums.**

**S2 Table. Functions of the 16 Model A genes.**

**S3 Table. The Model A score and the standard prognostic variables in each cohort.**

**S4 Table. Established prostate cancer markers as positive controls of the tumour-versus-normal analysis.**

**S5 Table. Replication of the TCGA consensus DEGs in GSE69223 and GSE70768.**

**S6 Table. Hallmark gene-set enrichment, tumour versus normal, in TCGA-PRAD, GSE69223 and GSE70768.**

**S7 Table. The 16 Model A genes: coefficients, bootstrap selection, fold change and replication.**

**S8 Table. Post hoc nested cross-validation of Model A in TCGA-PRAD, by repeat.**

**S9 Table. Genes kept in at least 20% of the outer models of the nested cross-validation.**

**S10 Table. Model A and Model B in development and validation.**

**S11 Table. Sensitivity, robustness and subgroup analyses of the Model A score.**

**S12 Table. Discrimination of each model in each validation cohort and pooled.**

**S13 Table. Gain in Harrell’s and Uno’s C from adding the Model A score.**

**S14 Table. Time-dependent AUC at 3 and 5 years in the validation cohorts.**

**S15 Table. Calibration slope of the unscaled Model A score in each cohort.**

**S1 Fig. ESTIMATE stromal and immune scores in paired normal and tumour samples.** Top, stromal score; bottom, immune score; TCGA-PRAD (52 tumour–normal pairs), GSE69223 (15 pairs) and GSE70768 (73 tumours with matched benign tissue). Lines join the two samples of one patient; bars are medians. Above each panel: the median within-pair change and the p value of the paired Wilcoxon signed-rank test, Benjamini–Hochberg adjusted over the six tests (BH). Scores are on each cohort’s own scale; GSE69223 scores come from probe-centred values, so only the within-pair contrast is interpreted. ESTIMATE, Estimation of STromal and Immune cells in MAlignant Tumor tissues using Expression data.

**S2 Fig. Selection of the elastic-net penalty in TCGA-PRAD (Model A).** Each point is one of 100 repetitions of 10-fold cross-validation: its lambda.min (top), the penalty with the smallest cross-validated partial-likelihood deviance, and its lambda.1se (bottom), the largest penalty within one standard error of that minimum. lambda.1se fell at the top of the penalty grid, where no gene is kept, in every repetition, so the pre-specified fallback, the median lambda.min (0.0956; orange line), was used for the final model. The penalty axis is on a log scale.

**S3 Fig. Decision curves for 3-year BCR in GSE70768 and GSE70769.** Net benefit of the clinical model with and without the Model A score, each refitted within the cohort, against treating all patients or none, at risk thresholds from 5% to 50%. Net benefit uses the Kaplan–Meier risk of BCR by 3 years among patients above each threshold. Patients (with BCR by 3 years): GSE70768, 110 (16); GSE70769, 86 (30). Exploratory: GSE54460 is excluded because its enrichment for recurrence distorts absolute risk, and GSE70769 was selected by its investigators for a 50% relapse rate, so its absolute risks share that caveat. Clinical model: grade group, pathological T stage, surgical margin and log2 PSA. BCR, biochemical recurrence; PSA, prostate-specific antigen.

## Notes

### Competing Interest Statement

The authors have declared no competing interest.

### Clinical Protocols

https://doi.org/10.5281/zenodo.25597760

### Author Declarations

No ethical approval or exemption was sought for this study, because it is a secondary analysis of publicly available, de-identified data from The Cancer Genome Atlas (TCGA-PRAD, via the Genomic Data Commons and cBioPortal) and the Gene Expression Omnibus (GSE70768, GSE70769, GSE54460, GSE116918 and GSE69223). Ethical approval and informed consent were obtained by the original studies before the data were deposited. No participants were recruited and no identifiable information was accessed.

